# Zero-shot Segmentation: Can General Purpose Image Generators Segment the Gallbladder from a Text Prompt? A Paired Evaluation Against Supervised and Promptable Models

**DOI:** 10.64898/2026.12.22.26371263

**Authors:** Ali Homaei, Ava Sajjadi, Sai Guna Vardhan Vudatala, Ahmad Choreim, Mostafa Rezaeitaleshmahalleh, Ali Tavakkoli, Farhad R. Nezami

**Author notes:** Corresponding author: Farhad R. Nezami.

## Abstract

**Background:** Semantic segmentation of surgical anatomy is important for computer-assisted surgery. However, training dedicated segmentation models requires extensive pixel-level annotations and computational resources. General-purpose generative image models offer an alternative by producing segmentation masks from natural-language instructions without task-specific training. This study evaluated the zero-shot performance of generative image models for gallbladder segmentation in laparoscopic cholecystectomy images and compared their accuracy with supervised and promptable segmentation models.

**Methods:** A total of 61 frames from 17 surgical videos in the publicly available CholecSeg8k dataset were evaluated using expert-reviewed reference masks, including 52 nonempty and 9 empty masks. GPT Image 2.5 and Gemini 3 Pro Image (Nano Banana Pro) segmented individual frames using the same core anatomical instructions, without task-specific training or spatial guidance. Their predictions were compared with supervised and promptable segmentation models. Performance was evaluated using Dice coefficient, intersection-over-union, 95th-percentile Hausdorff distance, average symmetric surface distance, and Surface Dice. Statistical analyses included frame-level and video-level comparisons, reference-quality sensitivity analyses, and exploratory investigations of segmentation failure mechanisms.

**Results:** Across 50 paired frames with nonempty reference masks, GPT Image 2.5 and Nano Banana Pro achieved mean Dice scores of 0.562 and 0.672, respectively. At the video level, Nano Banana Pro demonstrated higher Dice scores (Holm-adjusted p = 0.019), although this difference was sensitive to reference selection. Surface Dice at 2 pixels was higher for Nano Banana Pro across all 16 paired videos (Holm-adjusted p < 0.001). Supervised models achieved mean Dice scores of 0.871 for nnU-Net and 0.866 for DeepLabv3, with temporal overlap between training and evaluation data. Both generative models produced foreground on all nine frames with empty reference masks. Geometric analysis identified localization errors, incomplete anatomical coverage, and inaccurate boundary delineation.

**Conclusions:** General-purpose generative image models can segment the gallbladder from laparoscopic images using natural-language instructions alone. However, limitations in spatial localization, anatomical coverage, boundary accuracy, and foreground prediction restrict their reliability. Although these models may support expert-reviewed offline annotation, their current performance does not support applications requiring precise anatomical delineation or intraoperative guidance.

## 1 Introduction

Semantic segmentation of surgical anatomy is an important component of computer-assisted surgery, with applications in intraoperative guidance, surgical workflow analysis, and postoperative video analysis [1, 2]. In laparoscopic cholecystectomy, accurate identification of the gallbladder and surrounding anatomy is particularly important because safe dissection requires recognition of relevant anatomical structures before division [3]. However, surgical video presents substantial challenges for automated segmentation. Tissue deformation, variable illumination, smoke, specular reflections, occlusion, and poorly defined tissue boundaries can affect the appearance and visibility of anatomical structures across frames and procedures [2].

Supervised segmentation models can achieve high accuracy but typically require dense pixel-level annotations and task-specific training, making dataset development labor-intensive [4, 5]. Their performance may also decline when applied to anatomical structures or imaging conditions that differ from those represented in the training data, potentially requiring additional annotation or model adaptation [6, 7]. Although dedicated segmentation models can provide precise anatomical delineation, developing and maintaining a separate model for every new target or clinical application may be impractical.

Foundation models have been developed to reduce reliance on task-specific training and annotation. Segment Anything (SAM) and MedSAM enable segmentation through spatial prompts, while more recent approaches incorporate text prompts and vision-language models [8–12]. Specialized multimodal models such as LISA have demonstrated the ability to generate segmentation masks from language instructions using a trained segmentation mechanism [22]. General-purpose image-generation models have also been investigated for medical image segmentation. For example, Sugawara et al. evaluated zero-shot CT body-composition segmentation using Gemini 3 Pro Image to generate masks of skeletal muscle and adipose tissue [21]. Previous research has also examined general-purpose vision-language models for laparoscopic video analysis, including recognition and documentation tasks [13]. However, the performance of general-purpose image generators for direct segmentation of laparoscopic anatomy, particularly the gallbladder, remains insufficiently characterized.

This study evaluated the ability of general-purpose generative image models to segment the gallbladder in laparoscopic cholecystectomy frames using natural-language instructions alone. GPT Image 2.5 and Gemini 3 Pro Image (Nano Banana Pro) were evaluated using the same core anatomical instructions, without task-specific training, fine-tuning, reference masks, or spatial prompts. Their performance was compared with supervised segmentation models (nnU-Net and DeepLabv3), a text-prompted segmentation model (SAM 3), and an oracle bounding-box segmentation model (MedSAM). The study aimed to quantify segmentation accuracy, assess performance consistency across surgical videos, and characterize segmentation errors in spatial localization, anatomical coverage, and boundary delineation.

## 2 Materials and Methods

### Study design and dataset

This study used a paired experimental design to evaluate zero-shot gallbladder segmentation using two general-purpose generative image models. Supervised and promptable segmentation models served as comparators. The generative models received no task-specific training, fine-tuning, in-context examples, spatial prompts, or reference masks. All model predictions were evaluated using a common scoring procedure.

The publicly available CholecSeg8k dataset contains 8,080 annotated frames from 17 laparoscopic cholecystectomy videos, with an image resolution of 854 × 480 pixels [14]. The evaluation set was constructed by selecting every 20th frame from a previously defined test volume of 1,212 frames ordered by filename. The resulting sample comprised 61 frames from all 17 surgical videos. The expert-reviewed reference set included 52 nonempty and 9 empty gallbladder masks. Frames with empty reference masks were evaluated separately because an empty annotation does not necessarily establish anatomical absence.

### Reference standard

Reference quality was assessed for all 61 frames by a physician author. Frames were presented in randomized order, with identifiers, model predictions, and performance scores hidden during assessment. Reference annotations were classified according to boundary accuracy, anatomical visibility, and assessability. Two reference-quality sensitivity analyses were defined before the quality assessment. Analysis S1 excluded frames with major reference errors or visibility discrepancies, while S2 additionally excluded frames with minor boundary errors.

The reference standard was established through a retrospective two-stage expert review. In the first stage, a surgeon manually outlined the visible gallbladder or marked it as absent without viewing the dataset annotation. In the second stage, the surgeon compared the manual annotation with the CholecSeg8k annotation and selected the more appropriate mask. These selections constituted the reference set used for model evaluation. The surgeon had prior exposure to model predictions, reference annotations, and study results. Therefore, the assessment was not blinded. No independent second review or formal adjudication was performed. Sensitivity analyses assessed the influence of unresolved annotation disagreements on segmentation performance.

### Generative segmentation

Generative segmentation was defined as producing a gallbladder mask from a laparoscopic image using a natural-language instruction, as expressed in Equation (1).

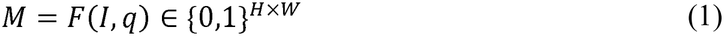

The input image, text instruction, and generative model are represented by I, q, and F, respectively. The generated output was converted into a binary segmentation mask. Figure 1 illustrates the overall workflow. Two generative image models were evaluated: GPT Image 2.5 (OpenAI, gpt-image-2.5-sunburst-2026-09-08) and Gemini 3 Pro Image (Google, gemini-3-pro-image-preview, Nano Banana Pro). Both models received individual laparoscopic frames and the same core anatomical instructions to generate a white gallbladder mask against a black background. Prompt wording and output constraints were adapted to each model. Neither model received reference masks, spatial prompts, or example segmentations.

**Figure 1.**
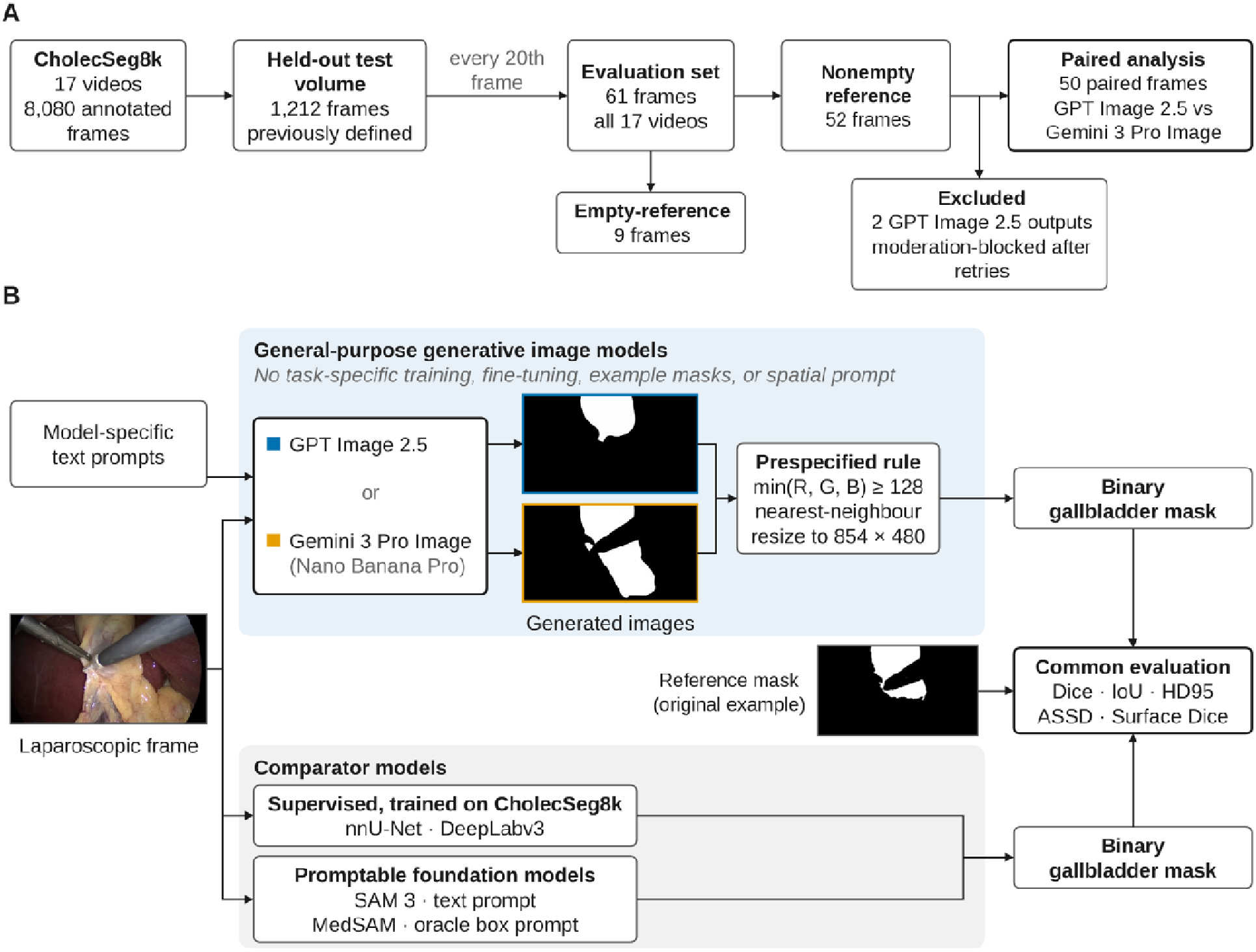
Study design and segmentation pipeline. Sixty-one CholecSeg8k frames from 17 surgical videos, including 52 frames with nonempty reference masks and 9 with empty reference masks, were evaluated using generative, supervised, and promptable segmentation models. The paired generative model comparison included 50 frames from 16 surgical videos. The reference mask illustrated in panel B is an original dataset example; evaluation used expert-reviewed reference masks. The laparoscopic frame and reference mask are from the CholecSeg8k dataset [14] (CC BY-NC-SA 4.0).

Gemini 3 Pro Image outputs were generated in January 2026, while GPT Image 2.5 outputs were generated in September 2026 using the image-edit endpoint. GPT requests used a resolution of 1536 x 864 pixels, maximum quality, an opaque background, and PNG output. One image was requested per primary request. Generated images were converted into binary masks using the fixed threshold defined in Equation (2).

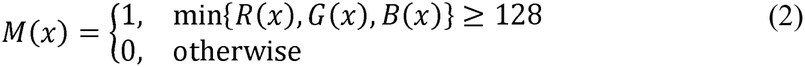

Pixels were classified as foreground when all three RGB channel values were at least 128. All remaining pixels were classified as background. Binary masks were resized to the original resolution of 854 x 480 pixels using nearest-neighbor interpolation. No morphological filtering, connected-component removal, or reference-guided correction was applied. Both generative models were evaluated using the same mask processing procedure.

Requests blocked by the provider’s moderation system were eligible for up to two additional identical requests under a retry protocol amended during data collection. The paired analysis included only frames with available predictions from both generative models. A worst-case sensitivity analysis evaluated the effect of missing predictions by treating unavailable GPT Image 2.5 outputs as empty masks.

### Comparator models

Supervised segmentation models were included to provide reference performance for task-specific gallbladder segmentation. The primary supervised comparator was a two-dimensional nnU-Net trained on 6,868 annotated non-test frames [15]. DeepLabv3 was evaluated using a ResNet-50 backbone initialized with COCO-pretrained weights [16]. A total of 688 frames from 10 complete clips were reserved for DeepLabv3 validation, leaving 6,180 frames for training. The model was trained for 60 epochs using combined cross-entropy and soft Dice losses. The checkpoint with the highest validation gallbladder Dice score was selected for evaluation.

Two promptable segmentation models were evaluated. SAM 3 received the text prompt "gallbladder" with a confidence threshold of 0.1 [17]. Additional diagnostic experiments evaluated alternative prompts, confidence thresholds, and positive controls on natural and surgical images. MedSAM received a tight bounding box derived from the original CholecSeg8k gallbladder annotation [9]. This spatial guidance makes MedSAM an oracle bounding-box comparator rather than a text-only zero-shot method. MedSAM predictions were generated only for frames with nonempty original annotations and evaluated against the expert-reviewed reference masks.

Predictions from a fully convolutional network (FCN) developed during previous internal research in our laboratory were included for descriptive comparison. The original FCN training protocol could not be recovered.

Training and evaluation frames for the supervised models originated from the same 17 surgical videos, although no evaluation frame was pixel-identical to a frame in the documented training pools. To assess the influence of temporal proximity, a nearest-frame baseline was constructed by transferring the reference mask of the closest available training frame to each evaluation frame. The exact training and validation assignments for the evaluated nnU-Net checkpoint could not be recovered. Therefore, supervised model performance was interpreted as within-dataset performance rather than generalization to independent surgical videos.

### Evaluation metrics

Segmentation accuracy was evaluated using the Dice coefficient and intersection-over-union (IoU), as defined in Equation (3).

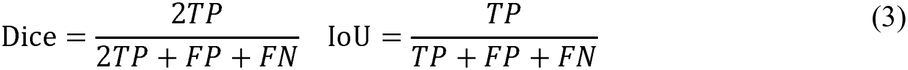

The variables TP, FP, and FN represent true-positive, false-positive, and false-negative pixels, respectively. Boundary accuracy was assessed using the 95th-percentile Hausdorff distance (HD95), average symmetric surface distance (ASSD), and Surface Dice at tolerances of 2 and 5 pixels. Surface Dice was calculated following the method described in [18]. HD95 was calculated from the pooled boundary distances in both directions. The boundary metrics are defined in Equations (4) through (6).

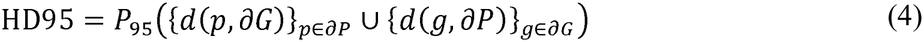

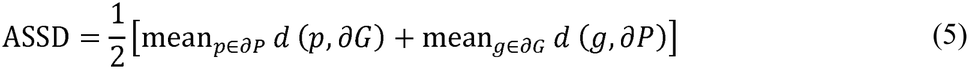

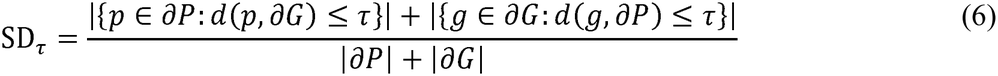

The variables P and G denote the predicted and reference masks, respectively. Boundary distances were measured in pixels at the original image resolution. Frames with empty reference masks were evaluated separately. Any predicted foreground was considered false-positive relative to the reference annotation. The false-positive area fraction was calculated as FP/(FP + TN), representing the proportion of image pixels classified as foreground when the reference mask was empty.

Empty-mask scoring followed the same rules across models. When both the predicted and reference masks were empty, Dice, IoU, and Surface Dice were assigned values of 1, while HD95 and ASSD were assigned values of 0. When only one mask was empty, Dice, IoU, and Surface Dice were assigned values of 0. HD95 and ASSD were assigned the image-diagonal distance of approximately 979.7 pixels.

### Statistical analysis

Paired comparisons between GPT Image 2.5 and Nano Banana Pro included frames with nonempty reference masks and available predictions from both models. Six segmentation metrics were evaluated: Dice, IoU, HD95, ASSD, and Surface Dice at tolerances of 2 and 5 pixels.

Paired differences were calculated as GPT Image 2.5 minus Nano Banana Pro. Statistical comparisons were performed using two-sided Wilcoxon signed-rank tests with Holm correction for multiple comparisons across the six metrics [19, 20]. Mean paired differences were reported with 95% confidence intervals estimated from 10,000 percentile bootstrap resamples using a random seed of 42. Frame-level bootstrap and source-video cluster bootstrap analyses were performed to estimate uncertainty.

To account for dependence between frames from the same surgical video, paired differences were averaged within each video. Each video received equal weight regardless of the number of included frames. Video-level differences were evaluated using exact Wilcoxon signed-rank tests with Holm correction. Confidence intervals were estimated by resampling video-level mean differences. Leave-one-video-out analyses assessed the influence of individual surgical videos on the results.

Foreground predictions on frames with empty reference masks were compared using exact McNemar tests. Comparisons involving supervised and promptable segmentation models were descriptive and were excluded from the six-metric hypothesis-testing family.

Sensitivity analyses evaluated the influence of reference quality, annotation uncertainty, and missing predictions. The S1 and S2 analyses retained their predefined frame exclusion criteria. Additional analyses excluded ambiguous annotations, examined frames with unchanged and replaced reference masks separately, and evaluated alternative reference masks for the three frames with inconsistent visibility assessments. A worst-case analysis treated the two unavailable GPT Image 2.5 predictions as empty masks.

Exploratory analyses examined target size, prompt wording, generation settings, repeatability, self-refinement, and geometric errors. Repeatability, prompt variation, and self-refinement were evaluated on a 15-frame subset selected during previous internal laboratory research according to Nano Banana Pro performance.

Segmentation failure mechanisms were investigated by measuring centroid displacement, mask area, width, height, bounding box edges, and spatial overlap. Oracle alignment using translation, uniform scaling, and independent horizontal and vertical scaling quantified the contribution of geometric errors. Boundary accuracy and contour characteristics, including solidity, convexity, and curvature, were evaluated before and after alignment. Alignment with unrelated reference masks from other surgical videos served as a negative control. The image processing pipeline was also examined for potential spatial displacement introduced during mask normalization and resizing.

The six-metric frame-level comparison using the original dataset annotations constituted the prespecified confirmatory analysis, with signed rank-biserial correlations reported as effect sizes. Analyses using the expert-reviewed reference masks, video-level comparisons, and additional failure-mechanism investigations were post hoc and exploratory. Statistical analyses were performed in Python 3.12 using NumPy, SciPy, and pandas.

## 3 Results

The evaluation set comprised 61 frames from 17 surgical videos, including 52 frames with nonempty reference masks and 9 with empty reference masks (Figure 1). GPT Image 2.5 produced usable outputs for 59 of the 61 frames. Three requests were initially blocked by the provider’s moderation system, corresponding to a first-request block rate of 4.9% (Wilson 95% CI 1.7 to 13.5%). One output was recovered after retrying. The paired comparison therefore included 50 frames with nonempty reference masks from 16 surgical videos. Supervised models and SAM 3 were evaluated on all 61 frames. MedSAM predictions were available for 50 of the 52 frames with nonempty reference masks.

Assessment of the CholecSeg8k annotations identified 37 acceptable references, 11 with minor boundary errors, 6 with major errors, and 7 with inadequate or missing annotations despite reported gallbladder visibility. Of these seven frames, five had empty annotations and two had small nonempty annotations.

The expert reference review retained 38 dataset annotations and selected 23 manual annotations, resulting in 22 effective reference changes. Three frames had inconsistent visibility assessments between the two review stages. Eight frames were identified as having unresolved reference ambiguity and were included in additional sensitivity analyses.

Across 50 paired frames with nonempty reference masks, Nano Banana Pro achieved significantly better segmentation performance than GPT Image 2.5 on five of the six evaluated metrics at the frame level (Table I, Figure 2). Mean Dice scores were 0.562 and 0.672 for GPT Image 2.5 and Nano Banana Pro, respectively, with a paired difference of −0.109 (95% CI −0.185 to −0.027; Holm-adjusted p = 0.003). Surface Dice at 2 pixels was 0.093 and 0.476, respectively (difference −0.383; Holm-adjusted p < 0.001). No statistically significant difference was observed for HD95 (132.3 versus 115.4 pixels; Holm-adjusted p = 0.194). GPT Image 2.5 achieved a Dice score at least 0.01 higher on 10 frames, differed by less than 0.01 on 4 frames, and scored at least 0.01 lower on 36 frames.

**Figure 2.**
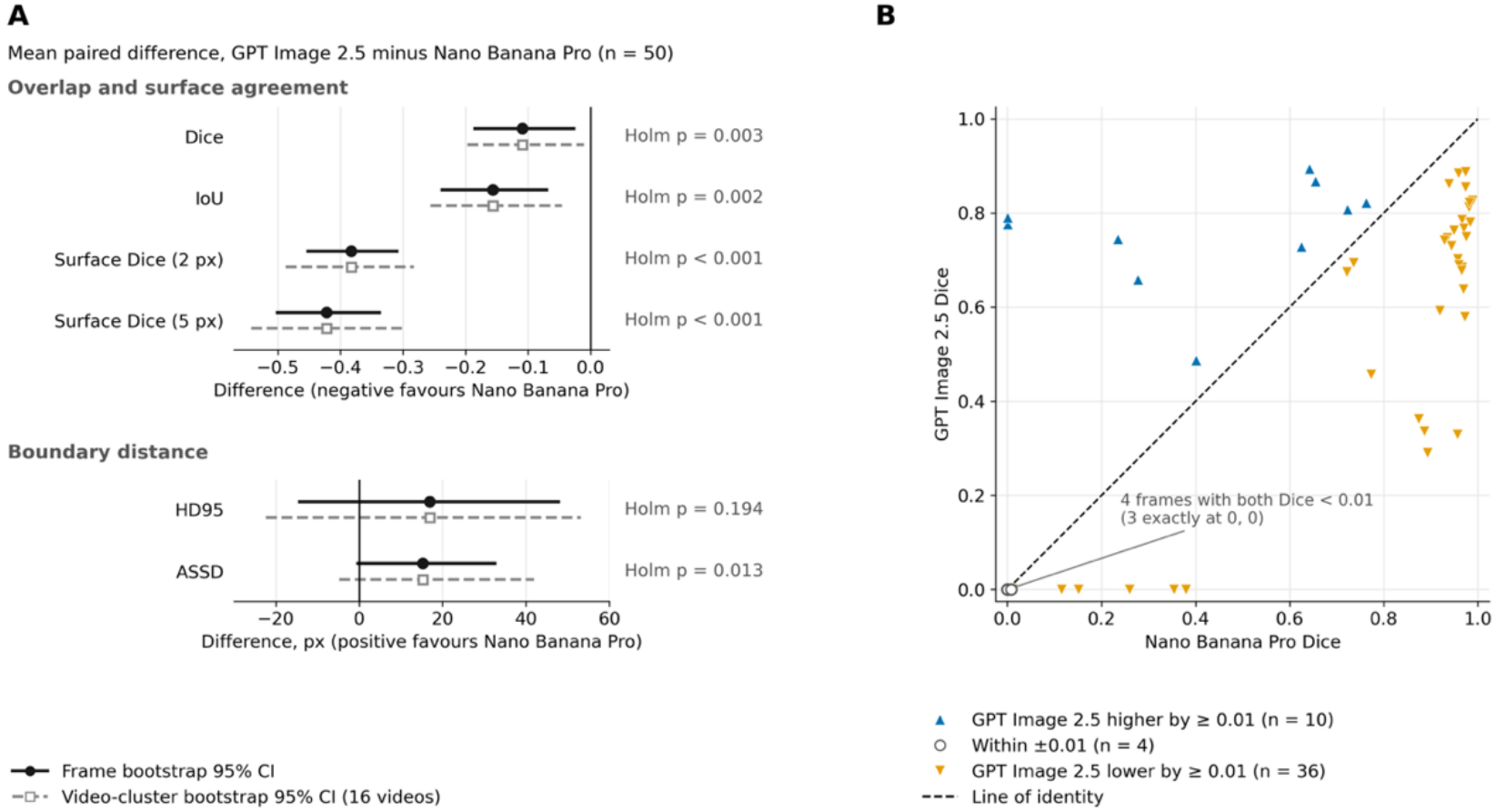
Paired segmentation performance of GPT Image 2.5 and Nano Banana Pro. (A) Mean paired differences with frame-level and video-cluster bootstrap 95% confidence intervals and Holm-adjusted frame-level p values across 50 frames from 16 surgical videos. (B) Frame-level Dice scores, with the dashed line indicating equal performance.

**Table I.** Paired segmentation performance of GPT Image 2.5 and Nano Banana Pro. Six segmentation metrics were evaluated across 50 paired frames from 16 surgical videos. Paired differences were calculated as GPT Image 2.5 minus Nano Banana Pro.

| **Metric** | **Mean** |  |  | **Bootstrap 95% CI of the difference** |  |  |  |
|  | **GPT Image 2.5** | **Nano Banana Pro** | **Paired difference** | **Frame level** | **Video cluster** | **Rank-biserial r** | **Holm-adjusted p** |
|---|---|---|---|---|---|---|---|
| *Overlap (higher is better)* |  |  |  |  |  |  |  |
| Dice | 0.562 | 0.672 | −0.109 | −0.185 to −0.027 | −0.197 to −0.011 | −0.54 | 0.003 |
| IoU | 0.450 | 0.606 | −0.156 | −0.238 to −0.071 | −0.256 to −0.046 | −0.57 | 0.002 |
| *Boundary distance in pixels (lower is better)* |  |  |  |  |  |  |  |
| HD95 | 132.3 | 115.4 | 16.9 | −14.3 to 47.8 | −22.3 to 53.2 | 0.21 | 0.194 |
| ASSD | 52.7 | 37.4 | 15.3 | − 0.3 to 32.5 | −4.8 to 41.9 | 0.44 | 0.013 |
| *Surface agreement (higher is better)* |  |  |  |  |  |  |  |
| Surface Dice @2 px | 0.093 | 0.476 | −0.383 | −0.452 to −0.310 | −0.487 to −0.283 | −0.97 | <0.001 |
| Surface Dice @5 px | 0.198 | 0.620 | −0.422 | −0.501 to −0.338 | −0.543 to −0.302 | −0.95 | <0.001 |

Confidence intervals were estimated using 10,000 percentile bootstrap resamples at the frame level and by source-video clusters. Reported p values are from two-sided frame-level Wilcoxon signed-rank tests with Holm correction. Differences were calculated before rounding. The expert-reviewed reference analysis was post hoc.

At the video level, Nano Banana Pro achieved higher Dice scores in 13 of 16 surgical videos, with a mean paired difference of −0.121 (95% CI −0.197 to −0.044; Holm-adjusted p = 0.019). The video-level IoU difference was also statistically significant (−0.174; 95% CI −0.267 to −0.078; Holm-adjusted p = 0.017). Surface Dice at both 2-pixel and 5-pixel tolerances favored

Nano Banana Pro across all 16 videos (Holm-adjusted p < 0.001 for both metrics). Differences in HD95 and ASSD were not statistically significant at the video level. Dice, IoU, and both Surface Dice measures remained statistically significant across all 16 leave-one-video-out analyses.

Sensitivity analyses demonstrated that the video-level Dice difference depended on reference selection. In contrast, differences in Surface Dice remained statistically significant across reference sets and sensitivity analyses, indicating greater consistency in boundary agreement than in overall spatial overlap.

Supervised segmentation models achieved higher mean Dice scores than both generative models on frames with nonempty reference masks (Table II, Figure 3). Mean Dice was 0.871 for nnU-Net, 0.866 for retrained DeepLabv3, and 0.863 for FCN, compared with 0.664 for Nano Banana Pro and 0.562 for GPT Image 2.5. MedSAM achieved a mean Dice of 0.873 using reference-derived bounding boxes.

**Figure 3.**
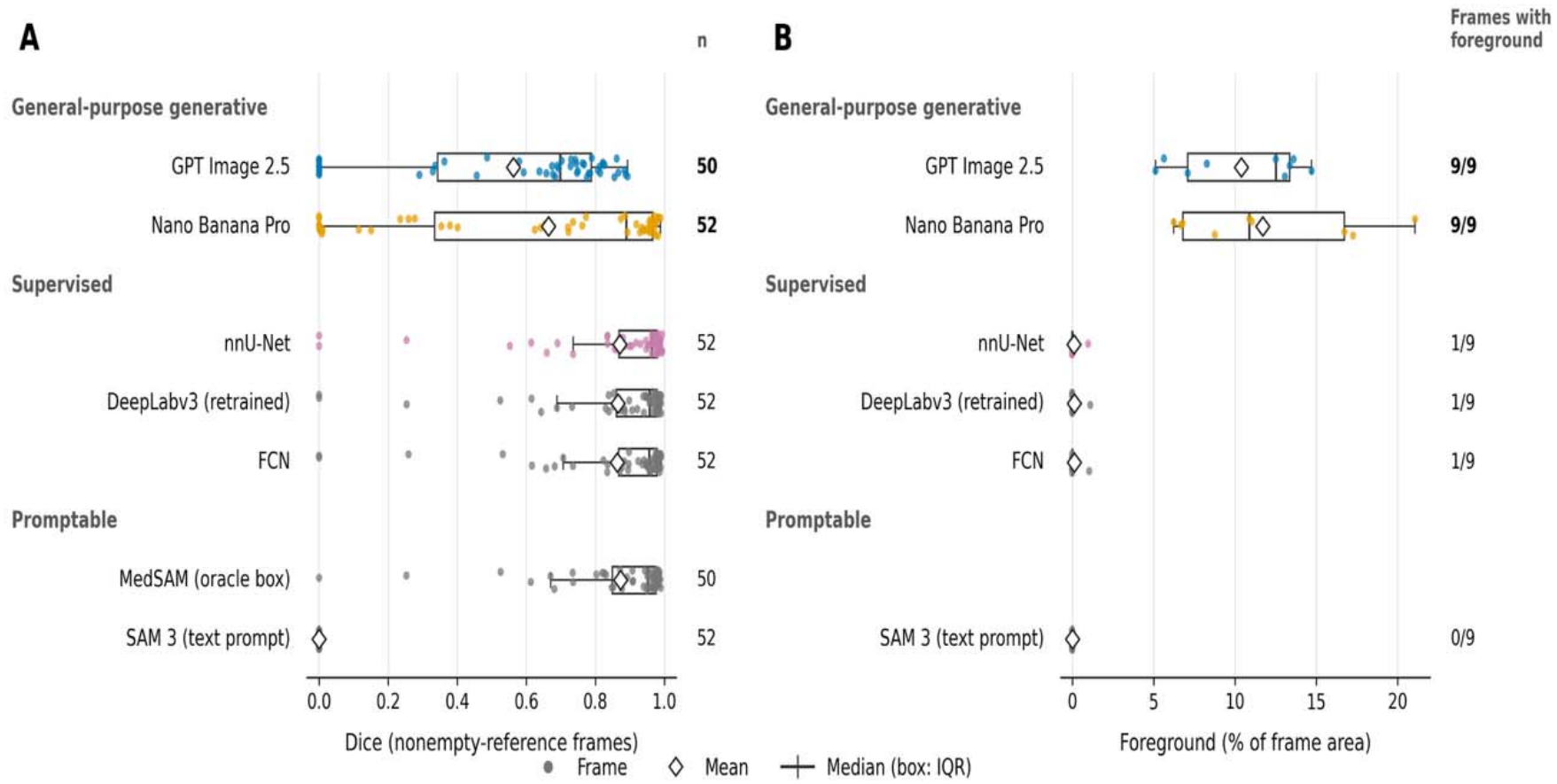
Segmentation performance across model families. (A) Frame-level Dice scores on frames with nonempty reference masks. (B) Foreground area as a percentage of image area on nine frames with empty reference masks. Diamonds indicate means, and boxes represent interquartile ranges with median values. MedSAM is excluded from panel B because it requires a reference-derived bounding box.

**Table II.** Performance of general-purpose generative, supervised, and promptable models for gallbladder segmentation. Dice, IoU, and Surface Dice at 2 pixels are reported for frames with nonempty reference masks. Foreground predictions are reported for frames with empty reference masks. Comparisons are descriptive.

| **Model** | **Task-specific training** | **Input guidance** | **Nonempty-reference frames** |  |  |  | **Empty-reference foreground** |
|  |  |  | **N** | **Dice** | **IoU** | **SD@2px** |  |
|---|---|---|---|---|---|---|---|
| *General-purpose generative* |  |  |  |  |  |  |  |
| GPT Image 2.5<sup>a</sup> | No | Text instruction | 50 | 0.562 | 0.*450* | 0.093 | 9/9 |
| Gemini 3 Pro Image (Nano Banana Pro)<sup>b</sup> | No | Text instruction | 52 | 0.664 | 0.*601* | 0.474 | 9/9 |
| *Supervised* |  |  |  |  |  |  |  |
| nnU-Net | Yes | None | 52 | 0.871 | 0.*817* | 0.*706* | 1/9 |
| DeepLabv3 (retrained) | Yes | None | 52 | 0.866 | 0.*810* | 0.*692* | 1/9 |
| FCN<sup>c</sup> | Yes | None | 52 | 0.863 | 0.*805* | 0.*676* | 1/9 |
| *Promptable* |  |  |  |  |  |  |  |
| MedSAM<sup>d</sup> | No | Oracle box | 50 | 0.*873* | 0.810 | 0.*667* | **n/a** |
| SAM 3<sup>e</sup> | No | Text prompt | 52 | 0.000 | 0.000 | 0.000 | 0/9 |

Values are mean scores. Empty-reference foreground is reported as n/9. □ Two moderation-blocked frames excluded. □ Previous internal laboratory research. □ Training protocol unavailable. □ Oracle bounding boxes derived from the original reference annotations; empty-reference performance not evaluated. □ No predictions above confidence threshold 0.1.

All 61 evaluation frames were within 80 ms of a frame in the documented nnU-Net training pool. Transferring the annotation of the nearest training frame directly to each evaluation frame yielded a mean Dice of 0.936 against the original CholecSeg8k annotations.

SAM 3 returned no gallbladder detections above the confidence threshold of 0.1, resulting in a mean Dice of 0.000. Diagnostic experiments confirmed successful object detection on natural and surgical positive control images. The maximum confidence score for gallbladder detection across the evaluated prompts was 0.038.

Representative segmentation examples illustrate differences in anatomical coverage, localization, boundary accuracy, and foreground predictions on frames with empty reference masks (Figure 4).

**Figure 4.**
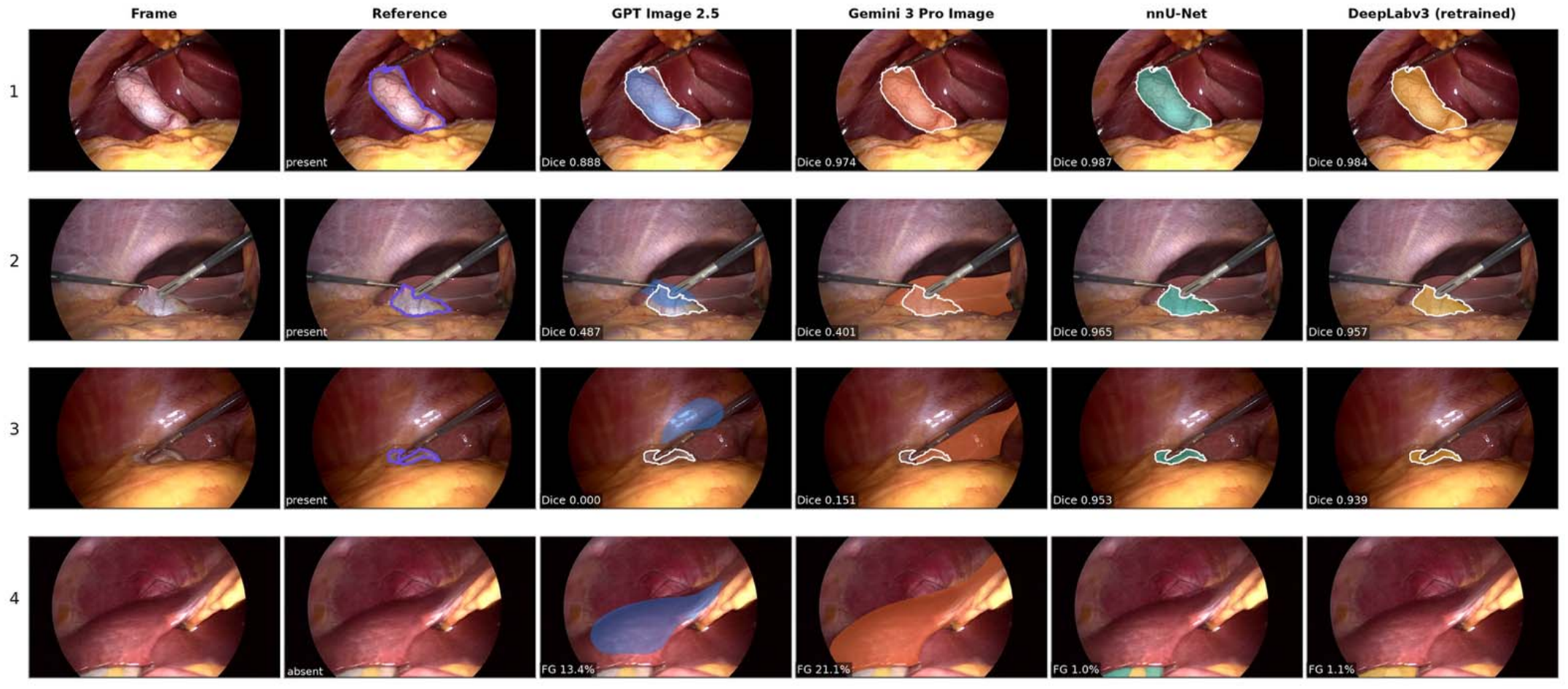
Representative examples of accurate segmentation, geometric misregistration, small-target failure, and foreground prediction on an empty-reference frame. White contours indicate reference boundaries. Dice scores and foreground area percentages (FG) are shown where applicable. Frames are from the CholecSeg8k dataset [14] (CC BY-NC-SA 4.0); overlays were added by the authors.

Both generative models produced foreground on all nine frames with empty reference masks (100%; Wilson 95% CI 70.1–100%). The mean predicted foreground occupied 10.4% of the image area for GPT Image 2.5 and 11.7% for Nano Banana Pro (Figure 3; Supplementary Table S1). No discordant pairs were observed between the two generative models (exact McNemar p = 1.000). Each supervised model produced foreground on one of the nine frames, while SAM 3 produced no foreground predictions. MedSAM was excluded from this comparison because it required a reference-derived bounding box.

Both generative models achieved their lowest mean Dice scores in the smallest reference-area quartile, corresponding to gallbladder masks occupying approximately 0.14–3.60% of the image area. Mean Dice scores in this quartile were 0.145 for GPT Image 2.5, 0.270 for Nano Banana Pro, and 0.936 for nnU-Net (Supplementary Figure S1). Reference mask area was positively correlated with Dice for GPT Image 2.5 (Spearman ρ = 0.377) and Nano Banana Pro (ρ = 0.388).

Under the S1 reference-quality criteria, the mean paired Dice difference was −0.155 across 40 frames (Holm-adjusted p < 0.001). Under the stricter S2 criteria, the difference was −0.094 across 29 frames (Holm-adjusted p = 0.054). Surface Dice at 2 pixels remained significantly lower for GPT Image 2.5 under both S1 and S2 criteria, with mean differences of −0.438 and −0.402, respectively (Holm-adjusted p < 0.001 for both; Supplementary Table S2).

At the video level, excluding frames with ambiguous reference annotations yielded a mean Dice difference of −0.118 (Holm-adjusted p = 0.025). Using alternative annotations for the three frames with inconsistent visibility assessments yielded a mean difference of −0.086 (Holm-adjusted p = 0.158).

When the two unavailable GPT Image 2.5 predictions were treated as empty masks, mean Dice scores across all 52 frames with nonempty reference masks were 0.541 for GPT Image 2.5 and 0.664 for Nano Banana Pro (Holm-adjusted p = 0.001). Surface Dice at both 2-pixel and 5-pixel tolerances remained significantly lower for GPT Image 2.5 across all evaluated sensitivity populations at both the frame and video levels.

Geometric analysis identified differences in localization, anatomical coverage, and boundary accuracy between the two generative models. GPT Image 2.5 predictions exhibited a mean video-level vertical centroid displacement of 43.2 pixels upward relative to the reference masks (Holm-adjusted p = 0.026). Among the 41 frames with overlapping GPT Image 2.5 predictions, the mean video-level displacement of the lower bounding box edge was 47.5 pixels upward, while the upper edge shifted downward by only 0.9 pixels. This pattern suggests incomplete coverage of the lower anatomical region rather than uniform upward displacement. No spatial overlap with the reference mask was observed in nine GPT Image 2.5 predictions and three Nano Banana Pro predictions.

Among 39 frames with GPT Image 2.5 Dice scores above 0.3, the median predicted-to-reference width and height ratios were 0.84 and 0.89, respectively. Across all 50 paired frames, oracle translation increased mean Dice from 0.562 to 0.670 for GPT Image 2.5 and from 0.672 to 0.736 for Nano Banana Pro. Combining translation with independent horizontal and vertical scaling increased mean Dice to 0.798 and 0.814, respectively, removing 53.9% and 43.3% of the initial mean Dice error. However, GPT Image 2.5 continued to exhibit lower Surface Dice at 2 pixels after alignment (difference −0.221; Holm-adjusted p = 0.039). GPT Image 2.5 predictions exhibited higher mean solidity (0.924 versus 0.820) and convexity (0.964 versus 0.833) than the corresponding reference masks across 50 frames, indicating smoother and more convex contours.

Negative control experiments demonstrated that unrelated reference masks from other surgical videos could achieve substantial overlap after geometric alignment, with mean median Dice scores ranging from approximately 0.51 to 0.70 across alignment conditions. Analysis of mask normalization and resizing showed that the mean vertical displacement introduced during postprocessing was less than 0.1 pixels for both generative models.

Reference-free self-refinement of GPT Image 2.5 did not improve segmentation accuracy. Across 15 selected frames, mean Dice decreased from 0.494 at round 0 to 0.401 at round 1 and 0.368 at round 2 (Supplementary Figure S2). After two refinement rounds, predicted masks shifted upward in 14 of the 15 frames, with a mean additional vertical displacement of 25.2 pixels.

Repeated generation under identical conditions produced variable segmentation masks, with a median within-frame Dice range of 0.062 across three independent requests (Supplementary Figure S3). Exploratory variations in prompt wording, generation quality, and model version yielded mean Dice scores ranging from 0.459 to 0.557. Differences in experimental conditions prevented direct comparison across all configurations.

## 4 Discussion

Both general-purpose generative image models produced recognizable gallbladder segmentation masks without task-specific training, but their segmentation accuracy remained lower than that of dedicated supervised models (Table II, Figure 3). Gemini 3 Pro Image (Nano Banana Pro) achieved higher overall segmentation overlap and more accurate anatomical boundaries than GPT Image 2.5. The difference in boundary accuracy remained consistent across surgical videos and reference-quality sensitivity analyses, whereas the difference in Dice was sensitive to reference selection. The failure-mechanism analysis identified inaccurate localization, incomplete anatomical coverage, and simplified contours as important sources of segmentation error. These findings suggest that the ability to generate recognizable anatomical masks does not necessarily translate into precise spatial delineation.

The performance gap should be interpreted in the context of the different training and input requirements of the evaluated approaches. Dedicated supervised segmentation models such as nnU-Net rely on pixel-level annotations and task-specific training. Approaches combining segmentation foundation models with vision-language models use a trained segmentation component to produce the final mask, with the language model providing guidance [12]. Text-prompted medical segmentation models also rely on prior medical image training and may use predefined anatomical categories [10, 11]. Previous research involving general-purpose vision-language models in laparoscopic video has examined tasks such as recognition and documentation rather than direct pixel-level segmentation [13]. In contrast, the generative models evaluated in this study produced segmentation masks directly from natural-language instructions without task-specific training or spatial guidance. However, the supervised models were evaluated on frames originating from the same surgical videos as their training data. Temporal overlap and consistency with the dataset’s annotation style may contribute to their higher segmentation scores. These comparisons are therefore descriptive and do not establish generalization to independent surgical videos.

The geometric analysis provides further insight into the limitations of generative segmentation. GPT Image 2.5 predictions tended to occupy a higher position in the image relative to the reference masks. However, this pattern was not explained by uniform spatial displacement. The lower mask boundary was displaced upward, while the upper boundary remained relatively stable, suggesting incomplete coverage of the lower anatomical region. Among predictions that overlapped the target, GPT Image 2.5 also tended to underestimate its size. Spatial translation and scaling accounted for a substantial proportion of the observed segmentation error, but differences in boundary accuracy persisted after alignment. GPT Image 2.5 produced smoother and more convex contours, which may limit its ability to represent irregular anatomical boundaries. Nevertheless, improvements following geometric alignment do not establish correct anatomical recognition, as unrelated masks can also achieve substantial overlap after alignment. The observed errors therefore involve both spatial localization and boundary representation, although their underlying semantic causes cannot be determined from the present analysis.

Both generative models demonstrated limited performance on small anatomical targets (Supplementary Figure S1). This limitation is particularly relevant in laparoscopic surgery, where anatomical structures may be partially visible or obscured by surrounding tissue. Another important finding was the production of foreground on all nine frames with empty reference masks. Although uncertainty in reference visibility prevents these predictions from being uniformly classified as anatomical hallucinations, the findings raise concerns about the ability of generative models to distinguish target presence from absence. Iterative self-refinement also failed to improve segmentation accuracy on the evaluated subset (Supplementary Figure S2). Without an independent source of anatomical feedback, repeated generation may reinforce or introduce segmentation errors rather than correct them.

Several limitations affect the interpretation of these findings. The evaluation included only 61 frames from 17 surgical videos within a single dataset and focused on one anatomical structure. The limited number of independent videos restricts statistical power and generalizability. The reference standard relied on retrospective assessment by a single surgeon with prior exposure to model predictions and study results. Independent blinded annotation, interobserver agreement, and formal adjudication were unavailable. Differences in annotation style and uncertainty in anatomical visibility may have influenced segmentation measurements. Although the Surface Dice findings remained consistent across sensitivity analyses, the statistical significance of the video-level Dice difference depended on reference selection. Analyses using the expert-reviewed references, video-level comparisons, and failure-mechanism investigations were post hoc and should therefore be interpreted as exploratory.

The stochastic nature of image generation introduces additional uncertainty because the main evaluation relied on one available prediction per frame. Repeated requests demonstrated variability in segmentation accuracy (Supplementary Figure S3). Provider moderation also prevented two GPT Image 2.5 predictions from being obtained. Differences in prompt wording, output constraints, generation settings, and evaluation dates prevent performance differences from being attributed solely to the underlying models. Updates to commercial model versions may further affect reproducibility. Comparisons with supervised models were limited by temporal overlap between training and evaluation data, while MedSAM received reference-derived spatial guidance unavailable to the generative models. The absence of SAM 3 detections under the evaluated configuration does not establish its inability to segment the gallbladder under other conditions. Finally, spatial and boundary distances were measured in pixels rather than physical units, limiting their direct clinical interpretation.

These findings suggest a limited but potentially useful role for general-purpose image generators in medical image segmentation. Their ability to produce approximate anatomical masks without task-specific training may support offline applications such as initial annotation followed by expert correction. However, their practical value in reducing annotation time and effort requires further investigation. Inaccurate boundaries, incomplete anatomical coverage, and unreliable foreground predictions on empty-reference frames remain important concerns for intraoperative applications. Future studies should evaluate independent surgical videos, additional anatomical structures, standardized prompting conditions, and independently reviewed reference annotations. Based on the present findings, general-purpose generative image models are not yet sufficiently reliable for applications requiring precise anatomical delineation or intraoperative guidance.

## 5 Conclusions

General-purpose generative image models can produce gallbladder segmentation masks from laparoscopic images using text prompts alone, without spatial guidance or task-specific training. However, both models achieved lower segmentation accuracy than dedicated supervised models under the evaluated conditions. Nano Banana Pro demonstrated better boundary agreement than GPT Image 2.5 across surgical videos and reference-quality sensitivity analyses. Inaccurate localization, incomplete anatomical coverage, and simplified anatomical contours contributed to segmentation errors. Both generative models also produced foreground on all nine frames with empty reference masks. Although generative segmentation may support expert-reviewed offline annotation, its current accuracy and reliability are insufficient for applications requiring precise anatomical delineation or intraoperative guidance.

## Data Availability

The source dataset (CholecSeg8k) is openly available at https://www.kaggle.com/datasets/newslab/cholecseg8k. Other data produced in the present study are available upon reasonable request to the authors.

## 7 Supplementary Figures

**Supplementary Figure S1.**
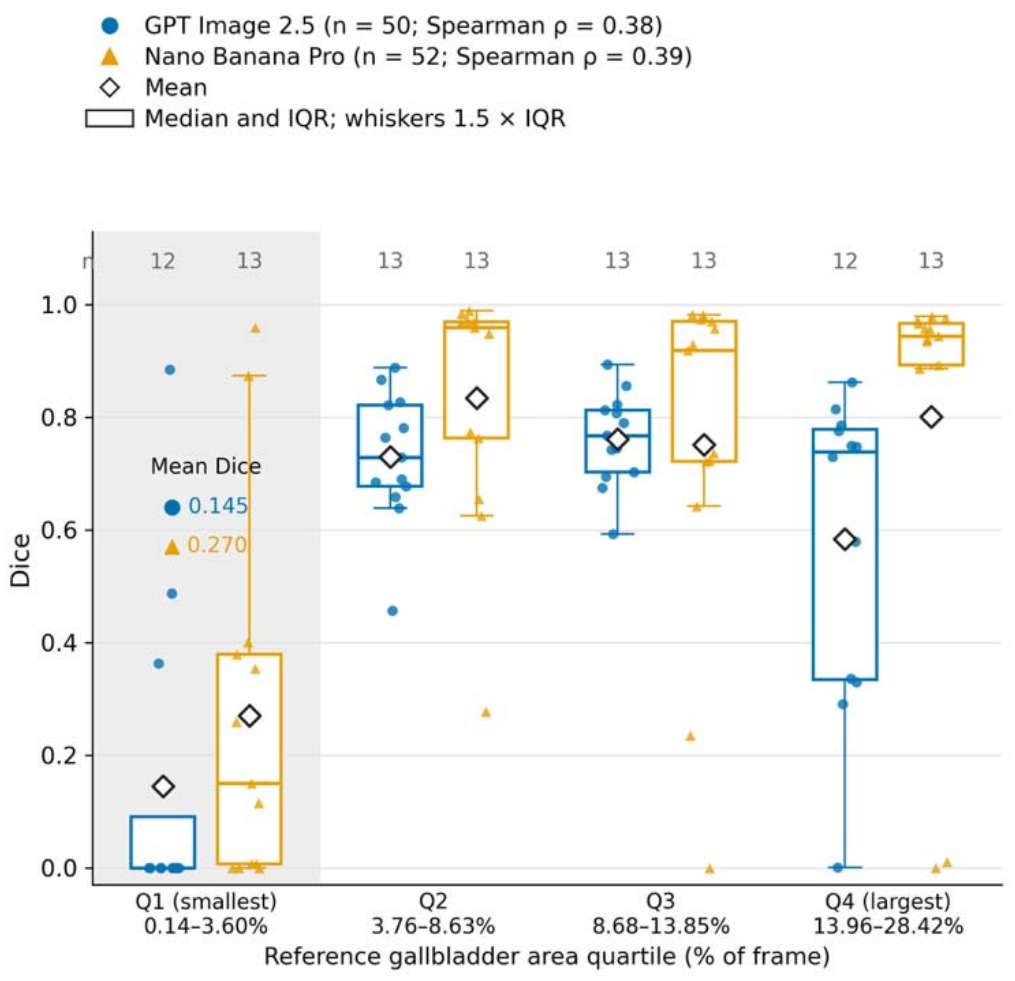
Segmentation performance by gallbladder size. Dice scores for GPT Image 2.5 (n = 50) and Nano Banana Pro (n = 52) across reference area quartiles. Points represent individual frames, diamonds indicate means, and boxes show medians and interquartile ranges.

**Supplementary Figure S2.**
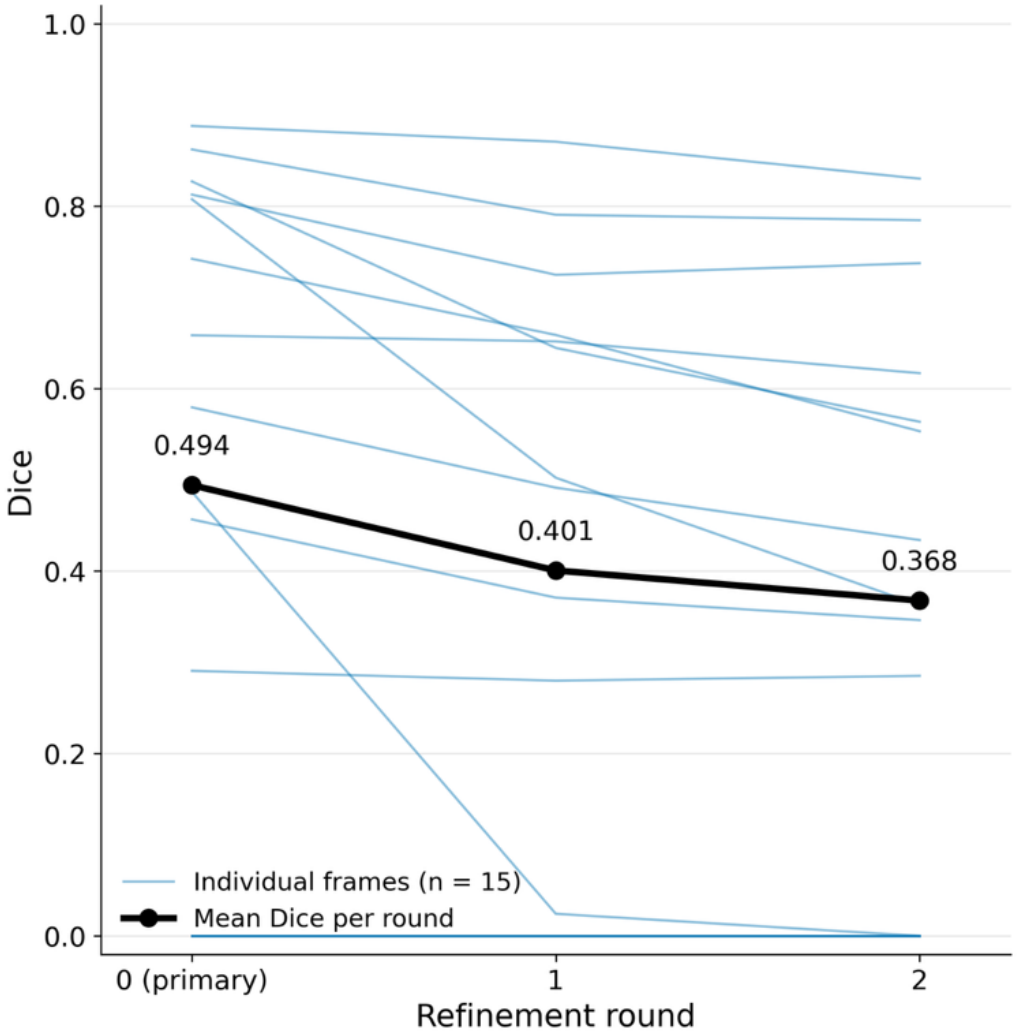
Reference-free self-refinement of GPT Image 2.5 segmentation masks across 15 selected frames. Individual trajectories represent frame-level Dice scores. Mean Dice decreased from 0.494 at round 0 to 0.401 at round 1 and 0.368 at round 2.

**Supplementary Figure S3.**
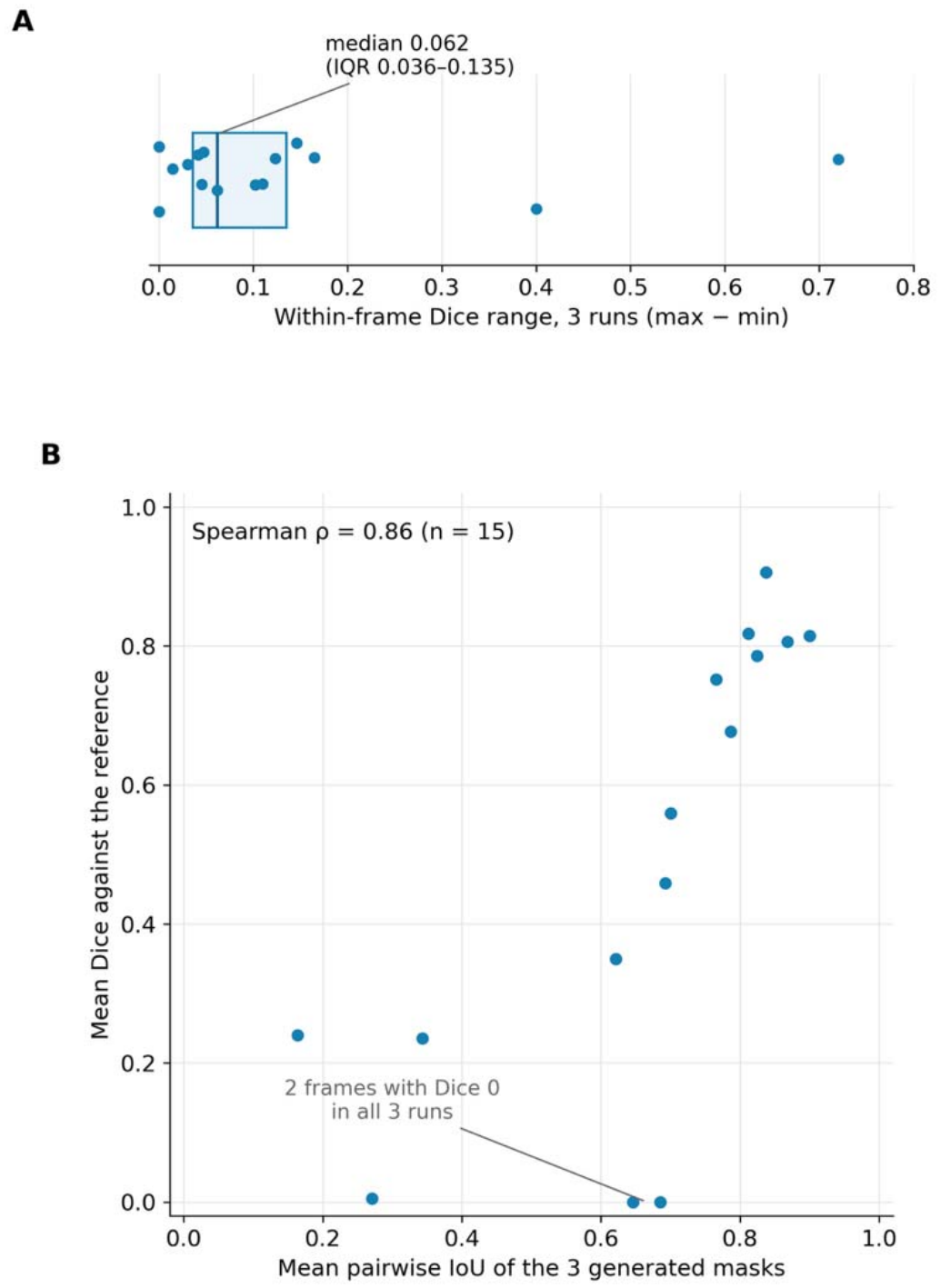
Repeatability of GPT Image 2.5 segmentation across 15 frames. (A) Within-frame Dice range across three independent generation runs (median 0.062; IQR 0.036–0.135). (B) Relationship between mean pairwise mask IoU and mean Dice against the reference mask (Spearman ρ = 0.86).

**Supplementary Table S1.** Empty-reference segmentation behavior.

|  |  | Frames with foreground | 95% Wilson CI |  | False-positive area fraction |  |
| Model | N | n/N | Lower (%) | Upper (%) | Mean | Median |
|---|---|---|---|---|---|---|
| *A. All nine empty-reference frames* |  |  |  |  |  |  |
| GPT Image 2.5 | 9 | 9/9 | 70*.1* | 100.0 | 0*.104* | 0*.125* |
| Gemini 3 Pro Image (Nano Banana Pro) | 9 | 9/9 | 70*.1* | 100.0 | 0.117 | 0*.109* |
| nnU-Net<sup>a</sup> | 9 | 1/9 | 2.0 | 43*.5* | 0.001 | 0.000 |
| DeepLabv3 (original study)<sup>a,b</sup> | 9 | 1/9 | 2.0 | 43*.5* | 0.001 | 0.000 |
| DeepLabv3 (retrained)<sup>a</sup> | 9 | 1/9 | 2.0 | 43*.5* | 0.001 | 0.000 |
| FCN<sup>a,c</sup> | 9 | 1/9 | 2.0 | 43*.5* | 0.001 | 0.000 |
| SAM 3 | 9 | 0/9 | 0.0 | 29.9 | 0.000 | 0.000 |
| *B. Reference-quality sensitivity subset S1* |  |  |  |  |  |  |
| GPT Image 2.5 | 6 | 6/6 | 61.0 | 100.0 | 0.090 | 0.077 |
| Gemini 3 Pro Image (Nano Banana Pro) | 6 | 6/6 | 61.0 | 100.0 | 0.115 | 0.088 |
| nnU-Net | 6 | 1/6 | *3*.0 | 56.4 | 0.002 | 0.000 |
| DeepLabv3 (original study)<sup>b</sup> | 6 | 1/6 | *3*.0 | 56.4 | 0.002 | 0.000 |
| DeepLabv3 (retrained) | 6 | 1/6 | *3*.0 | 56.4 | 0.002 | 0.000 |
| FCN<sup>c</sup> | 6 | 1/6 | *3*.0 | 56.4 | 0.002 | 0.000 |
| SAM 3 | 6 | 0/6 | 0.0 | 39.0 | 0.000 | 0.000 |

Section A includes all nine empty-reference frames. Section B includes six frames satisfying the S1 reference-quality criteria. N denotes the number of evaluated frames. Foreground indicates any predicted foreground. Confidence intervals were calculated using the Wilson method. False-positive area fraction is FP/(FP + TN). Both generative models predicted foreground on all nine frames (exact McNemar p = 1.000). Results are descriptive.
□ Supervised models evaluated on frames from the same surgical videos as their training data.
□ DeepLabv3 predictions from previous internal laboratory research.
□ FCN training protocol unavailable.

**Supplementary Table S2.** Sensitivity analyses of paired segmentation performance under reference-quality exclusions and worst-case treatment of missing outputs.

| *A. Dice and Surface Dice @2 px* |  |  |  |  |  |  |  |  |  |
| Analysis | Paired frames N | Dice |  |  |  |  |  | Surface Dice @2 px |  |
|  |  | Mean |  | Paired difference | 95% CI of the difference |  | Holm adjusted *p* | Paired difference | Holm-adjusted *p* |
|  |  | **GPT Image 2.5** | **Nano Banana Pro** |  | Lower | Upper |  |  |  |
|---|---|---|---|---|---|---|---|---|---|
| All paired frames | 50 | 0.562 | 0.672 | −0.109 | −0.185 | −0.027 | 0.003 | −0.383 | <0.001 |
| S1<sup>a</sup> | 40 | 0.586 | 0*.741* | −0.155 | −0*.226* | −0.081 | <0.001 | −0.438 | <0.001 |
| S2<sup>b</sup> | 29 | 0.569 | 0*.663* | −0.094 | −0.175 | −0.010 | 0.054 | −0*.402* | <0.001 |
| Worst case<sup>c</sup> | 52 | 0*.541* | 0.664 | −0.124 | −0*.205* | −0.037 | 0.001 | −0*.384* | <0.001 |
| *B. Other segmentation metrics* |  |  |  |  |  |  |  |  |  |
|  |  | IoU |  | HD95 (px) |  | ASSD (px) |  | Surface Dice @5 px |  |
| Analysis | Paired Frames N | Paired difference | Holm adjusted *p* | Paired difference | Holm adjusted *p* | Paired difference | Holm adjusted *p* | Paired difference | Holm adjusted *p* |
| All paired frames | 50 | −0.156 | 0.002 | 16.9 | 0.194 | 15.3 | 0.013 | −0.422 | <0.001 |
| S1<sup>a</sup> | 40 | −0*.210* | <0.001 | 36.7 | 0.016 | 19.9 | <0.001 | −0.478 | <0.001 |
| S2<sup>b</sup> | 29 | −0*.132* | 0.054 | 17.8 | 0.336 | 16.6 | 0.054 | −0.430 | <0.001 |
| Worst case<sup>c</sup> | 52 | −0.168 | <0.001 | 48.6 | 0.089 | 50.8 | 0.005 | −0.426 | <0.001 |

Differences are GPT Image 2.5 minus Nano Banana Pro. N denotes paired frames. CIs use 10,000 frame-level bootstrap resamples. P values are Holm-adjusted Wilcoxon tests. Negative overlap and positive distance differences favor Nano Banana Pro.
□ S1 excludes frames initially classified as having major reference or visibility errors.
□ S2 additionally excludes frames with minor boundary errors.
□ Two missing outputs were scored as empty masks. HD95 and ASSD used a 979.7 px penalty and normal-approximation p values.

